# A qualitative study of barriers and enablers to the implementation of aviation genomic surveillance for public health

**DOI:** 10.64898/2026.12.04.26369650

**Authors:** Augustin Martin, Alexander Linder, Gigi Gronvall

**Affiliations:** Department of Environmental Health and Engineering, Johns Hopkins Bloomberg School of Public Health, 615 N Wolfe St, Baltimore, MD 21205, USA; Johns Hopkins Center for Health Security, Johns Hopkins Bloomberg School of Public Health, Baltimore, MD 21202, USA

**Author notes:** Corresponding author: Augustin Martin.

**Keywords:** Aviation, genomic surveillance, implementation research

## Abstract

Analysis of biological samples from international travelers and wastewater from airplanes or airports can enable the detection of imported pathogens of concern, sometimes weeks before clinical surveillance. However, most initiatives implemented during the COVID-19 pandemic remained short-lived pilots. As countries seek to institutionalize these systems, empirical evidence on implementation barriers, enablers, incentives, and stakeholder perspectives in aviation settings remains limited.

We conducted semi-structured interviews with 25 experts across public health agencies, airports, airlines, private implementers, academia, funders and international organizations, spanning 11 countries. Transcripts were thematically analyzed using an implementation science approach informed by the 2022 Consolidated Framework for Implementation Research.

Programs were established under conditions specific to the COVID-19 pandemic period, facilitated by flexible funding options, institutional tolerance for risk, and individual champions able to advocate for the value of these programs. Participants from public health agencies demonstrated a good understanding of aviation partner priorities, which centered on anonymity, predictability of consequences following a detection, minimal operational burden, and the absence of imposed cost. Looking ahead, participants described international coordination and data sharing as unresolved, and maintaining workflows, relationships and know-how between emergencies as a condition for future preparedness. To our knowledge, this study offers the first cross-sector synthesis of determinants shaping institutionalization of genomic surveillance in airports.

## Introduction

International air travelers can contribute to the introduction of pathogens with epidemic or pandemic potential into new populations [1]. Surveillance of this transient population has historically involved identifying, assessing and quarantining symptomatic or exposed travelers, as described in the International Health Regulations (IHR) core capacities for points of entry [2]. Commonly employed non-invasive surveillance measures include the visual assessment of passengers for signs and symptoms indicative of infectious illness, as well as temperature screening to detect febrile individuals who may be carrying pathogens of public health concern. However, when intelligence on risk of importation is limited, and for pathogens with a high proportion of asymptomatic cases, this approach leaves substantial gaps in surveillance [3]. This means detection of imported pathogens relies on clinical surveillance which can take weeks to detect community circulation during the early, low incidence phase of spread [4]; therefore depriving policymakers of important information to guide response.

The COVID-19 pandemic prompted the development of methods and workflows for routine surveillance of infectious diseases among passengers at airports through molecular and genomic assays. These have taken two main forms, namely collection of respiratory specimens from individual passengers [5–8], and testing of wastewater from airplanes or the airport infrastructure [9,10]. These approaches have several possible advantages compared to traditional clinical surveillance, including the ability to detect asymptomatic infections, and to identify importation before significant community spread [11–13].

Empirical studies have demonstrated that pathogens can be detected in individual passenger samples (e.g. in nasal swabs) and wastewater [14], using PCR, targeted sequencing, and metagenomic screening assays. Some reports from previous implementations suggest that, once implemented, systems may operate with minimal impact on aviation operations [15], and that protocols could be transferable across settings [15,16]. Studies from the Centers for Disease Control and Prevention (CDC) support this by showing the sustained contribution of passengers to individual testing [17], logistical feasibility [17], and the ability of genomic surveillance to detect certain SARS-CoV-2 variants of interest weeks before clinical surveillance [18].

A survey-based study across the European Union has shown that most aviation-based wastewater surveillance initiatives have remained at the proof-of-concept stage [19]. Current efforts, including the Global Consortium for Wastewater and Environmental Surveillance for Public Health (GLOWACON), aim to support the institutionalization and coordination of aviation-based genomic surveillance systems globally, toward a global surveillance network [20]. Indeed, modeling studies have shown that such a system could substantially reduce detection delays for pathogens with pandemic potential, effectively strengthening capacities to respond to future pandemic threats [21,22].

The literature suggests that the institutionalization of these systems does not only depend on their technical feasibility, but also on sustaining large collaborations, navigating access constraints from aviation partners, and aligning incentives between public health and industry [9,23]. These determinants are briefly mentioned in individual studies but remain largely undocumented in the peer-reviewed literature. Indeed, a recent scoping review of aviation-based wastewater surveillance initiatives found that challenges relating to funding, political support and partnership were insufficiently described in the published literature [9]. To our knowledge, no study has systematically documented experiences and perspectives from the range of actors involved in aviation genomic surveillance, including public health institutes, private companies supporting sampling and testing, airlines, airports, academic groups, funders and international organizations. Specifically, as airports and airlines are essential partners in many initiatives, there is a need to document their perspectives, and the incentives to secure and sustain their participation.

Here we present a qualitative study of stakeholder perspectives on aviation-based genomic surveillance, examining the conditions under which these programs were created, how partnership and access constraints shaped their design, and the incentives supporting the participation of aviation partners. By distilling lessons learned, this study seeks to directly support the institutionalization of these systems.

## Methods

### Participant selection

Participants were recruited between October 1^st^ 2025 and June 30^th^ 2026 by the first author, through a combination of purposive and snowball sampling. An initial list of experts was identified through a desk review of the literature, and validated by individuals with direct experience in managing aviation-based genomic surveillance systems. They were contacted by email or LinkedIn messages, clearly describing the purpose of the study. Interviewed participants were asked to recommend relevant colleagues. The selection process aimed to ensure geographical representativity, and representation from the diversity of stakeholders involved in these systems, previously described [9]. Eligible participants were experts with past or current experience in aviation-based genomic surveillance policy, planning or implementation, across public and private organizations.

Sampling was guided by the concept of information power [24]. It presents the required sample size as a function of the quantity of information held by a sample. Given the research question, approach and cross-case strategy, a purposive sample of 25 participants was considered adequate. 25 participants represent approximately 25% of the number of experts contacted.

Participants were assigned to one stakeholder group based on the organization they were affiliated with when they acquired the experience relevant to this study. The retained groups are public health institutes, private implementing partners (supporting sampling and analysis), research and academic institutions (including governmental research institutes), airlines, airports, funders and international organizations (including an international organization with an aviation mandate and a supranational public health authority). These groups reflect the main roles in designing, authorizing and operating aviation-based genomic surveillance. Country was defined based on the location of the program the participant described. Participants from international organizations, funders or airline associations representing global groups of stakeholders were not assigned a country.

### Study design and data collection

Participants were individually invited to semi-structured interviews with the first author (A.M., a Ph.D. candidate, holding master’s degrees in virology and global health), held on Microsoft Teams, except for one interview which included two experts from the same organization. Interviews lasted between 30 and 45 minutes. No repeat interviews were conducted. Prior to each interview, participants were asked to provide consent to the recording. No field notes were taken during the interview. Each transcript generated by Microsoft Teams was proofread by the lead author against the recording.

The interview guide (S2 Appendix) was developed based on a review of the literature [9] and the Consolidated Framework for Implementation Research (CFIR). It was pilot tested by a group of four experts, including professors of epidemiology at the Bloomberg School of Public Health, and a high-level executive in a national public health agency with direct experience in building aviation-based genomic surveillance systems. It covered the inception and operation of these programs, the value and use cases of the data generated, its use in informing public health decisions, and future perspectives for the field. The findings reported here focus on: (1) facilitating factors for program creation, (2) perceptions of epidemiological use cases and value, (3) incentives for sustained collaboration with aviation partners, and (4) barriers and enablers to operation. Analysis of codes concerning the interpretation and use of surveillance data will be reported separately. Transcripts were not systematically validated after the interview by participants, though each participant was given the opportunity to comment on the manuscript prior to submission.

### Analysis of data and findings

A preliminary coding framework was developed from the interview guide and inductively updated based on a sample of seven transcripts, chosen to represent each category of participants. After de-identification, transcripts were coded independently by two researchers (A.M. and A.L.), using Dedoose (version 10.1.5), with differences resolved through a process of negotiated agreement. During the coding process, the codebook was inductively updated and enriched, to capture emerging insights and themes. Adjustments of the codebook systematically prompted a review of previously coded transcripts to avoid any discrepancy in the coding process.

Comparative analysis of codes was used to identify categories of codes in each main theme, and was informed by the CFIR Outcomes Addendum [25], distinguishing antecedent assessments, adoptability, implementability and sustainability. Findings were organized around these constructs, and determinants that span more than one are reported under the construct they fit best. Where participants expressed differing views on a topic, these are reported alongside the main finding. This CFIR-informed approach follows prior qualitative work on the implementation of genomic surveillance in specific settings, including a study in carceral settings [26].

Throughout the study, we followed the Consolidated Criteria for Reporting Qualitative Research (COREQ) to guide the reporting of methods and findings (S1 Checklist). Counts and the code matrix were produced in R (version 4.5.2) using tidyverse and ggplot2 packages.

### Ethics statement

The study was reviewed by the Johns Hopkins Bloomberg School of Public Health Institutional Review Board, and was determined not to constitute human subjects research (FWA #00000287). Interviews focused exclusively on participants’ professional expertise and experience. Participants gave verbal informed consent after a consent script was read aloud at the start of each interview, which was documented in the recording. Written consent was not obtained as the study was determined not to require IRB oversight.

## Results

### 1. Participant characteristics

We conducted interviews with 25 respondents, consisting of a purposive sample of participants from different stakeholder groups involved in aviation-based genomic surveillance. **Table 1** presents the characteristics of participants. They represented a wide range of stakeholders involved in systems design, authorizations and operation, including public and private partners. Interviewees were representative of 11 countries, covering four World Health Organization (WHO) geographic regions: the Eastern Mediterranean Region, the Region of the Americas, the European Region and the Western Pacific Region. However, the sample is weighted towards perspectives from the United States, as 36% of participants represented this country. Four participants from international organizations (n=3) or an airline association (n=1) were not associated to any country as they represented global groups of stakeholders.

**Table 1.**
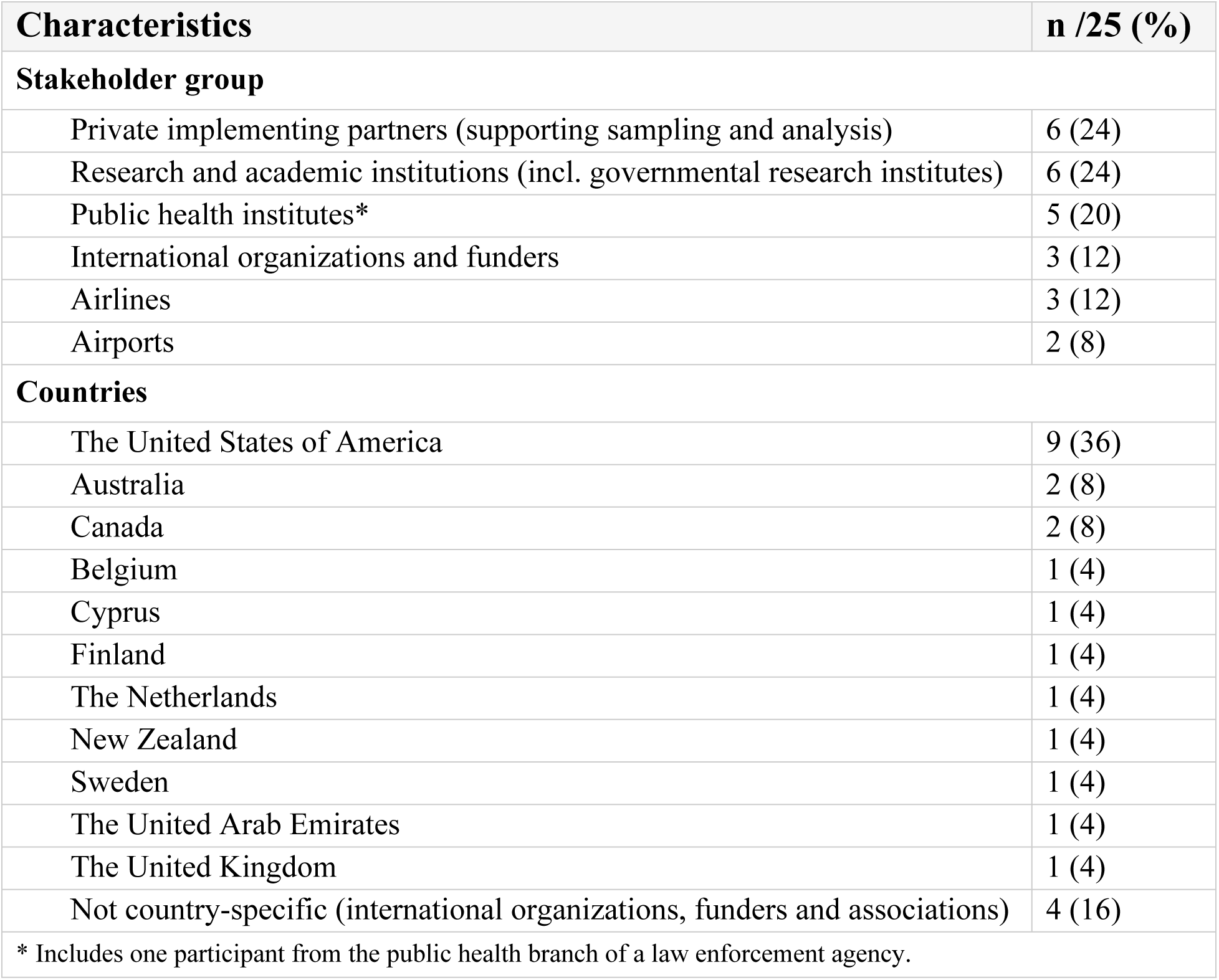
Number of participants per country and stakeholder group.

| **Characteristics** | **n /25 (%)** |
|---|---|
| **Stakeholder group** |  |
| Private implementing partners (supporting sampling and analysis) | 6 (24) |
| Research and academic institutions (incl. governmental research institutes) | 6 (24) |
| Public health institutes* | 5 (20) |
| International organizations and funders | 3 (12) |
| Airlines | 3 (12) |
| Airports | 2 (8) |
| **Countries** |  |
| The United States of America | 9 (36) |
| Australia | 2 (8) |
| Canada | 2 (8) |
| Belgium | 1 (4) |
| Cyprus | 1 (4) |
| Finland | 1 (4) |
| The Netherlands | 1 (4) |
| New Zealand | 1 (4) |
| Sweden | 1 (4) |
| The United Arab Emirates | 1 (4) |
| The United Kingdom | 1 (4) |
| Not country-specific (international organizations, funders and associations) | 4 (16) |

\* Includes one participant from the public health branch of a law enforcement agency.

Among participants, experience with wastewater surveillance in aviation settings was more represented than experience with individual testing of international passengers. In our sample, only the United States’ system included individual passenger testing at scale, and contributed most insights on this approach, although questions on the comparative value of both approaches were asked to other participants without direct experience. In this study, we report findings for genomic surveillance, across both approaches. Where participants highlighted meaningful differences between the two, findings are presented separately.

### 2. Antecedents Assessment - Perceived value and use cases of aviation genomic surveillance

Participants broadly agreed on the value of aviation genomic surveillance. 24 out of 25 respondents described at least one valuable epidemiological use case. The two most commonly mentioned were early warning signal for the importation of pathogens, and gathering information on their global circulation. This was mentioned by participants across public health, private partners, academic and aviation organization. Early warning was described by 18 participants, spanning five categories of stakeholders; though it was said to be dependent on sufficient sampling frequency and integration with community-based wastewater surveillance. Awareness of pathogen circulation, particularly for countries where reporting is piecemeal or delayed, was described by 16 participants. There was disagreement among respondents regarding the most valuable use case between these two. Two further use cases were more specific and described by a smaller number of participants. Variant characterization was described by 14 participants. Contribution to decisions on vaccine strains was described by eight respondents. This last use case was valued for allowing collection of samples, including live samples from nasal swabs, which are often difficult to obtain from the origin country. Participants pointed to the significant contribution of these samples to influenza and SARS-CoV-2 booster formulation decisions in the USA.

For use cases aimed at using the data to guide specific public health response activities, the breadth of participants’ support narrowed. Using detections to inform local surveillance and response was discussed by only six participants, all from public health agencies and international organizations. Rather than systematically enabling early and targeted response, given the transient nature of passengers, these participants highlighted its value as a comparator. Indeed, they saw value in distinguishing what is being imported from what is already established in the community, for variants and for markers of antimicrobial resistance. Surveillance in this setting was perceived as a source of information for local policy, and as an opportunity to apply testing or metagenomic tools that would not be warranted in clinical settings. Wastewater surveillance and individual passenger testing were not perceived as equally actionable. Since individual testing is accompanied by metadata on traveler’s provenance and destination, it provides more granularity on signal attribution, in particular for connecting passengers. Biobanking them after collection can allow retrospective analysis of passenger provenance. For both approaches, though, timing was the principal qualification: by the time a detection from airport samples is characterized, a pathogen may already have been circulating in the community for several days.

### 3. Adoptability - Facilitators for program creation, political and financial buy-in

We explored factors associated with the creation of genomic surveillance programs in aviation settings, and those contributing to obtaining political buy in from decision makers. Themes and illustrative quotes are presented in **Table 2**.

**Table 2.** Themes and main findings regarding the adoptability of aviation-based genomic surveillance programs.

| **Theme** | **Codes** | **Selected illustrative quotes** |
|---|---|---|
| **Crisis conditions as catalyst** | • Trigger event<br>• Institutional tolerance for risk | • “It evolved to where this became a focus for our public health agency […] where there were some new variants coming out of China and there was a significant increase in importation of COVID from China.” (Airline)<br>• “I don’t think that during times of peace or normal time when nothing was pandemonium, this would have happened the way it did.” (Public Health)<br>• “What made the program successful early on was that we didn't spend years trying to design the perfect system before getting started. We developed a pilot, evaluated what worked, made adjustments, and built on the results. The pandemic gave us an opportunity to move quickly in ways that normally would have been difficult.” (Public Health) |
| **Cross-sector leadership** | • Cross-sector leadership | • “There will be that one person who is thinking about the cool stuff, the innovation stuff. So it’s very hard to find. But if you find that person […] you can use them as your champion.” (Private Partner) |
|  |  | • “It just requires […] a dedicated stakeholder who’s able to speak both the technical language, the epidemiological language, the public health side, and who is able to traverse all of the landmines you’ll hit trying to deploy this.” (Private Partner) |
| **Political and institutional support** | • Political support<br>• Value demonstration<br>• Framing appealing to political audiences | • “It’s very hard to get money and sell that to policymakers, because people don’t want to pay for prevention.” (Public Health)<br>• “So once they [governmental health authority] saw these results and the impact they could make use of, we got the buy-in from them. We also presented to them the benchmark of what other people around the world are doing.” (Public Health) |
| **Financial support and procurement mechanisms** | • Initial funding mechanisms<br>• Low cost | • “So during COVID-19 we had a wastewater monitoring program which was fully funded […] and we also had some degree of research budget that allowed us to look at some of the broad ranging questions associated with wastewater surveillance, one of which was the potential to use it at border settings or in transport settings” (Public Health)<br>• “In my perspective it’s not expensive. If you have to screen every person coming off the plane with a swab or something else, yeah, that’s much more expensive.” (Public Health) |
| **Pre-existing capacities, relationships and frameworks** | • Prior relationships with relevant stakeholders<br>• Existing legislative frameworks<br>• Previously established capacities | • “In [participant’s country] and a couple of other countries, the airlines and the public health have existing relationships outside of a pandemic. We became on each other’s speed dial during the pandemic, but because we do contact tracing […] we have pre-existing relationships.” (Airline)<br>• “In [participant’s country] we have an infectious disease law that allows the health authorities to take samples without consent in certain cases. But it appeared quite quickly that we are not allowed to take airplane samples in that particular situation.” (Public Health)<br>• “Our biggest success is this public-private-private partnership [...] being able to have private partners that can innovate and bring new approaches to the government, while the government has the resources as well as the jurisdiction to implement this at a large scale. We are able to scale this quickly and effectively, and it becomes a cost savings program for the government. I don't think you would have seen it happen as quickly and as efficiently with just one or the other.” (Private Partner) |
| **External guidance and support from other jurisdictions** | • Support from international partners<br>• International / local guidance | • “So we started our project because the European Union actually recommended that wastewater from aircraft coming from countries other than the European Union should be monitored for SARS-CoV-2.” (Public Health)<br>• “When we designed this sampler […] we made it publicly available. […] we’ve probably shared the drawings and passed on the manufacturers’ details with maybe about 10 or 12 jurisdictions that have been procured their own device.” (Airline) |

Across respondents, the COVID-19 pandemic was described as a catalyzer for the creation of these programs by lowering barriers to action. It heightened the receptivity of policy makers to this innovative approach, as it was filling a critical gap: gathering information on SARS-CoV-2 variant importation in a context where traditional surveillance could not ascertain whether variants had already crossed borders until weeks later. The pandemic created an environment characterized by a greater tolerance for uncertainty, which supported swift actions and innovation which might have otherwise taken years to implement. Several experts from public health agencies also described more flexible funding streams than these institutions would allow in non-pandemic times, and the importance of flexible procurement mechanisms in facilitating rapid implementation. The funding and impetus that supported program emergence were tied to the emergency, and several participants described them as fading once it receded. Respondents described the central role of cross-sectoral leadership in the creation of these programs. This was often spearheaded by champions, who could be from public health agencies, private companies, and aviation partners (airports and airlines). They were characterized by their leadership, institutional credibility, and willingness to advocate for the programs’ value within and beyond their organizations. Importantly, it also required an interest in innovation, and the ability to evolve across scientific spheres, government, and industry.

Demonstrating value was itself described as challenging. One participant compared prevention-oriented surveillance to security intelligence work, where the events they avert are rarely noticed. Advocacy was perceived as most effective when carried through narratives that can appeal to groups across the political spectrum, and when backed by evidence and examples of successful initiatives from other nations.

While programs were innovative at their onset, they relied on capacities and relationships established before the pandemic. Flexible sources of funding, validated methods for community-wide wastewater surveillance, existing laboratory equipment and consumables, and existing relationships between public health agencies, aviation partners and sometimes private companies delivering sampling and sequencing services, were all described as important in facilitating their emergence. Several participants, all describing the US-based program, mentioned public-private partnerships as central to program creation, with private companies contributing innovation and speed and public health agencies providing resources and authority to implement at scale.

In several cases, relationships between public health agencies and airlines had been established before the pandemic through experience with passenger contact tracing, although participants described the level of trust as variable across countries and jurisdictions. Capacities for community wastewater surveillance did not always transfer directly to the aviation context: in one country, legislation permitting environmental sampling for community wastewater was not considered to extend to aircraft sampling. The comparatively low cost of sampling in airports was also described as an argument for advocacy, one participant contrasting it with the cost of wastewater surveillance across dozens of community treatment plants. Support from other countries and regional guidance were similarly perceived as facilitating factors, providing methods, tools, and proofs of implementation that could be leveraged for political buy-in and implementation. An example of this is the airplane wastewater collection device designed by an airline, and provided to other countries, along with technical guidance, and which is now produced commercially.

### 4. Implementability - Operational and organizational factors shaping system design

Participants described the design of these programs as not only shaped by epidemiological considerations, but also by available partnerships and what access needed to be obtained. Themes and illustrative quotes are presented in **Table 3**.

**Table 3.** Themes and main findings regarding the operational and organizational factors shaping system design.

| **Theme** | **Codes** | **Illustrative quotes** |
|---|---|---|
| **Number and diversity of partners required** | • Required partnerships<br>• Involvement of several authorities<br>• Permissions required for sampling | • “Convincing the airlines was the hardest part. In fact it was so hard that in the meantime we decided to start a different approach. Instead of collecting from planes […] we started collecting from triturators […]. And so there it meant working with another set of people, the people that are responsible for the triturator. But typically those were easier to convince than the airline” (Private Partner)<br>• “...and then you need permission from all the aircrafts that are landing, which can raise issues, whereas if you're doing it at the terminal or the airport level, you're […] not picking on certain people and, as I said, a lot of people aren't using the toilet untill they arrive anyway.” (Public Health) |
| **Physical access to collection points** | • Airside and facility access<br>• Access to sampling points | • “having to go on the tarmac as a non credited person creates a lot of challenges getting approvals and time, which, again, if you’re sampling outside the airport, you don’t need any of that security clearance or being accompanied.” (Public Health) |
| **Staffing, training and workspace requirements for collection** | • Operational burden | • “we had to train the people on the ground, right, the operators to perform the collection. So we had to go multiple times to [the airport] […] we had developed a little device to collect, so we showed them how to use it. We did a lot of fitting tests and so on.” (Private Partner)<br>• “this was totally new to the airport and to the operation team at the airport, especially those who are working with the aircraft to connect the pipe or the hose to extract the sewage […]” (Public Health) |
| **Trade-offs between epidemiologic value and operational feasibility.** | • Sampling strategy<br>• Operational burden | • “for us the important thing was to be able to isolate the traveler signal from everything else […] it was actually in some situations very easy to do because the triturator in the terminal is only dedicated to international flights.” (Private Partner)<br>• “we can’t do every flight of every airline and test them all. It’s just not cost-wise and logistically the best approach. So we have the sentinel being the airport.” (Airline)<br>• “there is also a lavatory wastewater truck that collects sewage from different aircrafts, which could be an option for composite samples. But we found that collecting a sample from the truck is quite difficult and not safe.” (Public Health) |
| **Durability of access arrangements** | • Airside and facility access<br>• Leadership turnover | • “You have security issues when you’re collecting from a flight because you need to collect airside […] Turning that around in the event of a new pandemic where you may have to do it within a week could be difficult. You still have to go through security even if there’s a pandemic.” (Public Health)<br>• “If you're trying to stand up a relationship in the middle of a response, you're probably too late. So having that sort of always on, warm relationship with the airlines and with the airports is really helpful and I think a strategic value of the program also.” (Public Health)<br>• “So and then the last challenge, I think, is the same thing that I'm proud of, getting the airports to continuously cooperate with you is hard. They constantly are changing management.” (Private Partner) |

The number and type of partners was described as influencing the level at which samples were collected in system designs. One private implementing partner highlighted that convincing airlines can prove challenging, motivating a transition of the program from individual planes to triturator sampling; an intermediate collection point for pooled samples, which does not require airline involvement. One airline participant, in hindsight, said their program had become focused on the aircraft and that they should have encouraged airport-level sampling earlier. Similarly, individual testing required sustained recruitment of travelers, which several participants described as difficult, and was cited as a reason some programs favored wastewater collection instead.

Physical access was presented as a separate constraint. Sampling on the airside required security clearance, which respondents described as difficult and slow to obtain, with one noting that badging a member of staff took several weeks. Collection from sampling points outside the secure perimeter was not subject to these requirements, which was described as one reason airport-level sampling was sometimes preferred. One participant contrasted seeking agreement from multiple truck operators and from each landing aircraft with sampling at terminal level, describing the latter as easier to implement because it provided broader coverage, rather than selecting particular flights or origins. Yet, participants described this ease as a trade-off, as broader coverage came at the expense of specificity, and higher levels of aggregation introduce uncertainty about the population represented by a sample.

Anticipating these constraints was described as necessary for preparedness. Security clearance cannot be easily compressed, and one participant observed that obtaining it within a week during a new pandemic would be difficult, since the requirement would apply regardless of the circumstances. The constraints on access therefore also constrain how swiftly systems could be activated. Relationships, security clearances, operational agreements, trained personnel and established workflows are slow to build and were described as important to maintain between emergencies.

### 5. Sustainability - Incentives for collaboration with aviation partners

We explored factors supporting the sustainability of programs, starting with incentives for the continued participation of airlines and airports in aviation-based genomic surveillance. Some of these, notably anonymity, also shaped initial agreement. The incentives are presented in **Table 4**.

**Table 4.**
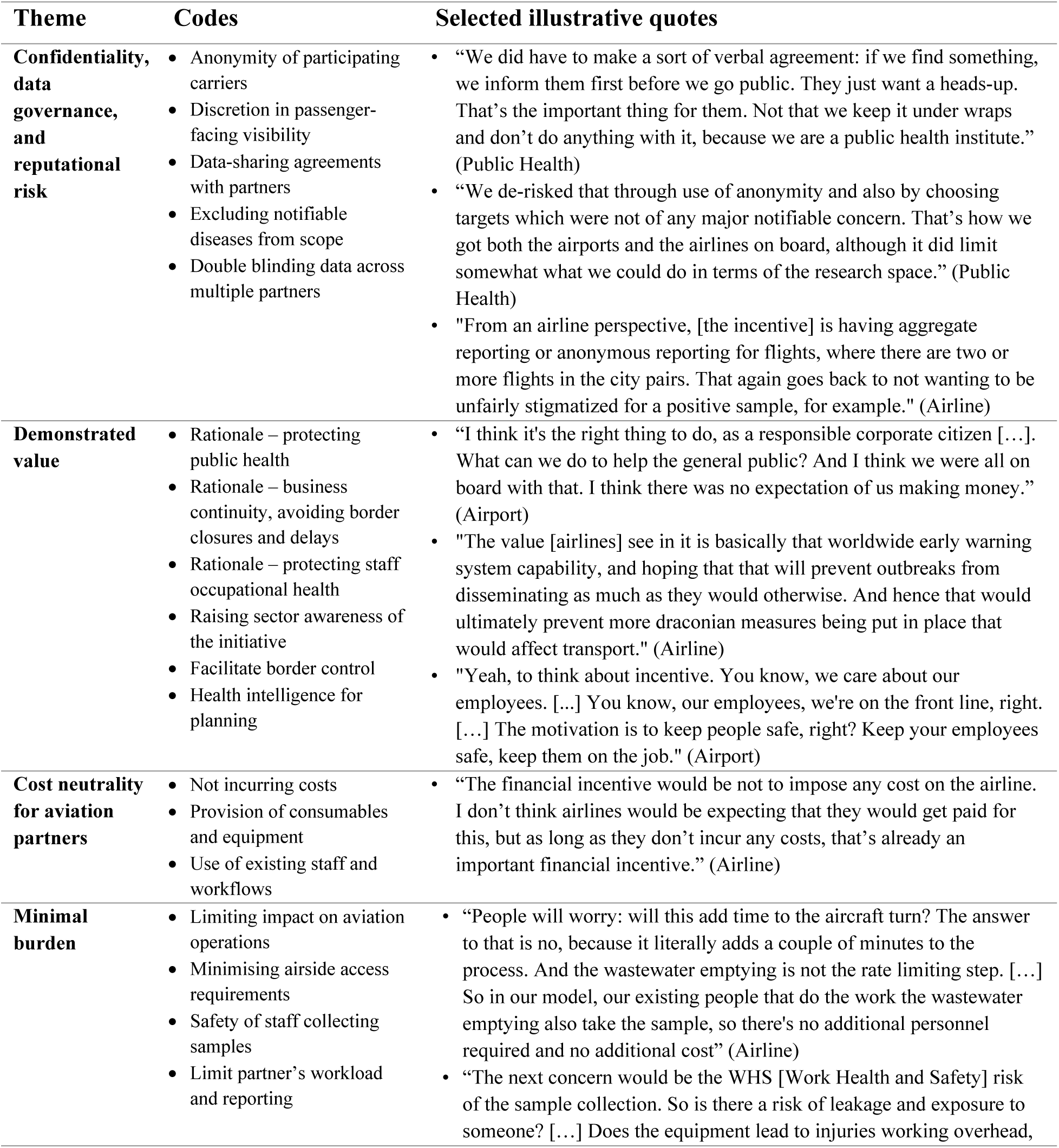
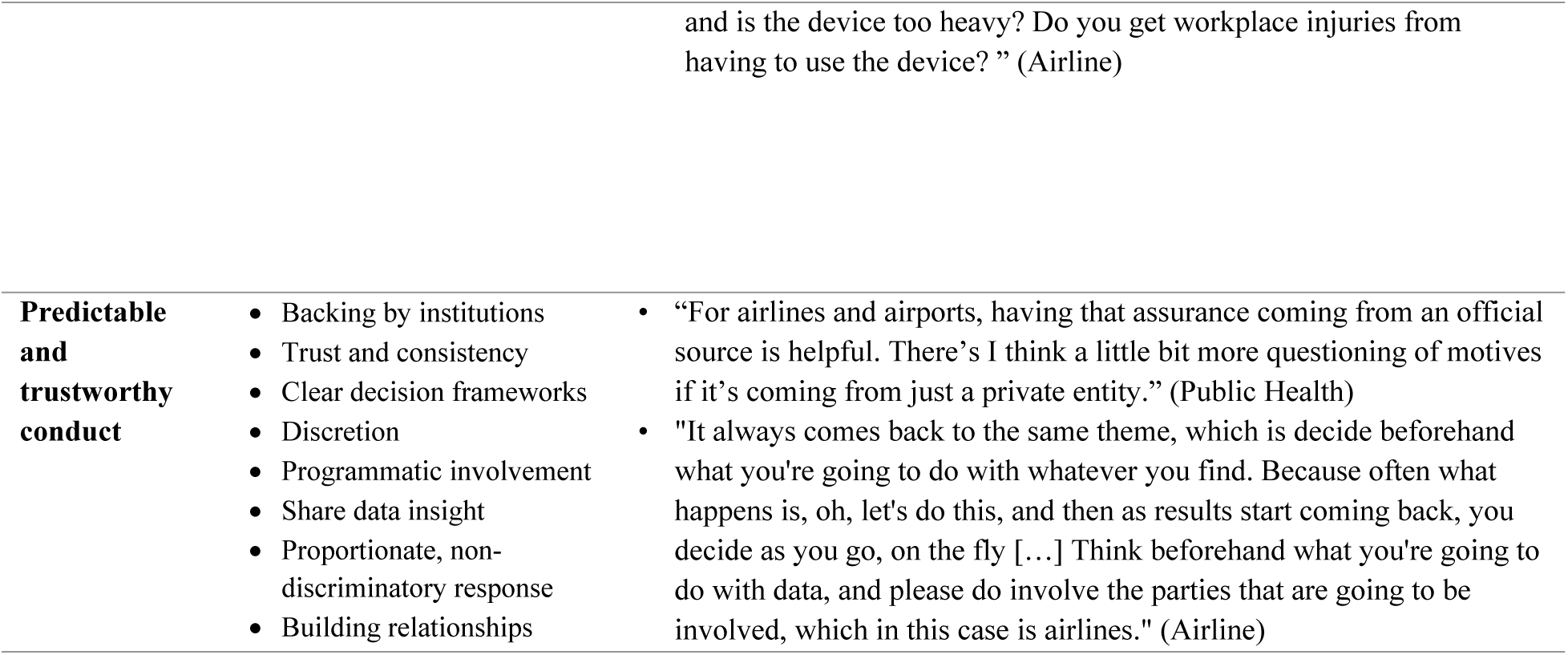
Themes and main findings regarding the incentives for the participation of airlines and airports.

Aviation respondents, including airlines and airports, expressed a clear willingness to contribute to common public health efforts during crises, and described a shared understanding of the societal value of these systems. A clear incentive in that regard was the direct outreach of national public health authorities, with narratives that emphasized the need to protect passenger and population health. This also extended to protecting the health of aviation staff, which was mentioned as a priority. Outside of acute response contexts, the case was harder to make.

The main rationale described for long-term commitment was business continuity. Respondents from airlines recognized that genomic surveillance can facilitate their operations. One airline official described how it was used to clear planes as COVID-free during the pandemic, avoiding lengthy individual testing of passengers. More broadly, several participants described surveillance in aviation as information that could support more informed and proportionate decisions in a future emergency, and as such a potential incentive for aviation partners to remain involved between crises. Surveillance could potentially help avoid unnecessary disruption to travel, such as border closures and flight suspensions. One participant from a public health agency described the initial border health strategy as reactive and piecemeal, and suggested that knowing whether a variant had already crossed borders could have supported a more coherent response. Two participants noted that restrictions remain appropriate when an outbreak cannot be contained at its source, and for highly contagious and highly pathogenic threats.

Airlines and airports were described as having different roles in these programs, with different priorities. Airport participants characterized their contribution primarily as providing access to the infrastructure they already operate, and described working with public health agencies as a routine part of that role. For airlines, detections can be linked to an identifiable airplane and route, and anonymity was described as important by every airline participant. Participants attributed this to concerns around brand image due to the risk of being unfairly associated to the importation of infectious diseases. While participants suggested double blinding as an effective strategy, including multiple carriers so that results could be aggregated, they also noted that anonymity is not always achievable. It is achievable on routes served by several carriers and effectively impossible where a single carrier operates a route.

Several elements were described as obstacles to participation. These included shifting organizational priorities as the emergency receded, concerns about business and operational consequences, and the absence of agreed decision frameworks.

All three airline participants mentioned the importance of limiting the operational impact of surveillance. They emphasized that collection should not require grounding, or extend aircraft turnaround times. In practice, collection added only a few minutes to wastewater servicing without adding any time to airplane turnaround, though one airline participant noted that misconceptions persist and need to be dispelled. More generally, awareness of aviation surveillance was described as limited among airlines, with one airline participant advocating for greater outreach.

For a wastewater sampling program led by an airline, safety of staff involved in sample collection was described as a precondition. Leakage, biohazard exposure and injuries from working overhead were identified as the principal risks, and informed the design of the collection device developed by that airline. Participants also valued the ability provided by the data to anticipate changes affecting their operations, in particular with regards to their workforce and information supporting network planning.

Financial incentives, understood as direct payments, were not described as important. One airport participant stated that no monetary benefit was received or expected, while an airline participant reframed the question directly, describing the relevant financial incentive as the absence of incurred cost to them, rather than the presence of compensation. Consistent with this, participants described the provision of consumables and the integration of collection into existing workflows and staffing as the practical form this incentive can take.

Being able to anticipate what response will follow detections was described as a central enabling factor across stakeholder groups. Airlines mentioned that creating decision frameworks, with procedures that would follow the detection of a specific pathogen, would be a powerful incentive for their participation. This responds to a concern about decisions taken reactively, with respondents referring to the experience of countries subjected to travel restrictions after reporting a variant. However, one participant observed that no government can promise never to use a detection to suspend flights, since the situation may require it.

One public health participant described the same problem from the other side, as a tension between securing participation and maximizing public health value. They described a pilot program that relied on anonymity and on choosing targets that are not of major notifiable concern to secure participation, which somewhat limited what the program could examine. For another participant, this tension was less constraining, as they were only asked to give airport partners advance notice before dissemination of results to maintain trust, though they stressed that as a public health agency, limiting the release of information was not possible.

Respondents from airlines repeatedly emphasized the importance of being involved early in the design of these systems. One participant described it as a pre-condition to foster trust-based relationships with airlines, and secure their participation. They noted that important questions emerge from having airlines at the table from the outset, rather than being consulted after decisions have been taken.

Public health participants demonstrated a broad understanding of these priorities, raising almost all of the same incentives. **Fig 1**. represents the mention and relative emphasis placed on each incentive by stakeholder group, for descriptive purposes. Given the small number of aviation participants, we do not draw conclusions about the relative weight each group placed on particular incentives. The frequency with which a theme was mentioned in an interview does not necessarily reflect its relative importance to participants.

**Fig 1.** Matrix of codes related to incentives for aviation partners, across respondents from airlines, airports and the public health sector (public health agencies, or governmental research organizations).

### 6. Sustainability - Future perspectives toward globally coordinated efforts

Participants raised three main considerations for the future of genomic surveillance in aviation settings: the design of future surveillance systems, the coordination of initiatives at international level, and the preservation of essential capacity between emergencies.

Regarding system design, participants recommended a layered architecture, whereby a routine, continuous sampling layer is able to trigger confirmatory surveillance. In this context, passenger and aircraft samples could be collected and stored until a signal warrants testing and analysis. Layers were described as needing to remain nimble and responsive to each other, so that a wastewater signal can focus individual testing toward specific regions, for instance. Several participants recommended against systematic screening of every arriving flight in favour of a risk-informed approach, monitoring the global situation and targeting high-consequence pathogens and flights from flight origins of concern. Participants noted that a system integrating clinical surveillance, community wastewater surveillance, and airport-based surveillance was desirable, and not yet deployed at scale.

Respondents described the question of the coordination of international efforts as unresolved. The Global Consortium for Wastewater and Environmental Surveillance for Public Health was presented as the current center of efforts to fill this governance vacuum, and was credited by many participants with legitimizing the field and connecting countries. Views on it were contrasted: one participant described it as moving beyond its original SARS-CoV-2 scope and expected aviation-based genomic surveillance to expand as a result, while others noted that voluntary participation means no single actor is clearly in charge. One participant presented the options as a choice between a top-down approach that requires agreement among many parties, and takes time, and a bottom-up approach in which a smaller number of countries begin, and others join. Several participants considered the World Health Organization (WHO) to be the natural structure for the coordination of global efforts, although one respondent highlighted that no guidance had been issued outside a pandemic context, and another that its role had become limited by funding. Respondents recommended running supranational coordination and country-to-country projects in parallel, implementing systems regionally where global coordination is not yet feasible. Participants raised the importance of funding the network as a global health security capacity, and one added that it should be mainly financially supported by high-income countries and should include nodes in low- and middle-income settings.

Data sharing was described as an unmet requirement for a global surveillance network. A central problem, according to one participant, is the absence of a centralized system through which countries can report their results, noting that reporting is a sensitive matter for many governments. Another participant highlighted several important questions that remain open: who is in charge, where resources come from, how data are shared and who owns it. One national institute described wanting to coordinate data communication mainly nationally, given that findings can generate public concern and affect sectors like tourism. One participant described returning findings to the countries in which a signal appeared to originate, including where that country was not itself aware of it, as an approach worth generalizing. Participants also called for minimum standards allowing results to be compared across laboratories, with the caveat that any threshold should not exclude countries unable to run metagenomic assays. Even when samples are not like-for-like, matched analyses across collaborating projects were recommended. Current solutions for sharing genomic data in the absence of global standards are only partially successful, and include sharing information on signals rather than raw data according to one participant.

Finally, participants raised the importance of maintaining capability between emergencies. Programs that maintained standing workflows, retained know-how, and kept airport and airline relationships described being able to restart screening within days. For individual testing, one private implementing partner described the operational arrangements developed during the pandemic as a repeatable playbook, including the placement of collection points after customs and best practices for the staff conducting sampling. Eight participants, mostly from public health agencies, described securing stable funding as a challenge once emergency support ended or came under political pressure. Participants also noted that mandates and policy need to be established outside of emergencies rather than produced ad hoc during one. Where value could not be demonstrated to airlines, public health authorities and government bodies, participants described programs ending.

## Discussion

This study shows that across participants, there is a broad understanding of the value of genomic surveillance in aviation. Qualitative data on the determinants of implementability, and perspectives from a wider range of stakeholders in these systems are lacking in the peer-reviewed literature [9]. This study participates in filling this research gap by looking at aviation-based genomic surveillance systems through an implementation science lens, including a broad range of stakeholders, across multiple global regions, and with expertise across individual testing and wastewater surveillance implementation.

Most respondents supported the value of aviation-based genomic surveillance for early warning and tracking globally circulating pathogens. Our findings are consistent with Zakaria et al. who looked at how public health decision makers operationalise wastewater surveillance through scenario exercises [27]. In this study transport hub monitoring was considered a valuable use case across settings. Our results also show that perspectives were more nuanced on the translation of data into public health action. Participants mentioned the data as particularly useful as a comparator to establish the timing of pathogen introduction, and specific use cases like the collection of samples to guide vaccine development, and evaluation of interventions. This builds upon a previously published scoping review of aviation wastewater surveillance, which showed that only 5% of peer-reviewed studies described how the data was used to inform public health decision making [9].

Program creation relied on emergency funding, flexible procurement mechanisms, pre-existing capacities, relationships, and cross-sector leadership by champions in public health agencies and private partner organizations, able to advocate internally for the initiatives. Investing in continued relationships across the public and private sector, including aviation partners, could reduce the reliance on champions and make these systems more resilient to changes in leadership.

Partnerships constrained the very design of aviation-based genomic surveillance systems, such as the level at which wastewater samples were collected, and, where relevant, the availability of locations for collecting nasal swabs from passengers. Sustaining relationships between public health and aviation partners, alongside operational capacity, is essential and cannot be compressed in a pandemic. Zakaria et al. also highlighted that short term community wastewater surveillance pilots funded through emergency appropriations are unlikely to support long term integration [27], and identified coordination problems across public health, laboratory and environmental authorities, and infrastructure constraints centred on sewer coverage [27]. Our findings extend this by showing that in aviation settings, implementation depends not only on funding and political support but on securing agreement from private and industry actors, as well as access to sites controlled by airport and airline security requirements. This is consistent with a study conducted at Berlin Airport [23], which stressed that such systems should be treated as long-term public health infrastructure rather than temporary tools deployed during emergencies.

Securing and maintaining these collaborations relies on a shared understanding of partners’ priorities. Public health agencies and research organizations showed a broad understanding of airline and airport priorities, constraints they face, and incentives for their involvement. Anonymity was considered important by every airline participant. They described achieving it by involving several carriers so that results are aggregated, though it can be difficult to guarantee where a single carrier served a route, which makes it a property of how sampling and reporting are designed, rather than an assurance.

Designing systems to be cost-neutral for partners was regarded as important, though direct financial compensation was not seen as necessary. Cost-neutrality for partners does not remove the cost of the program itself, and the need for funding to ensure its sustainability. Sampling, laboratory analysis, data analysis and coordination still require resources, which in some programs were covered by public health agencies or funders, and several participants described securing stable funding as a challenge to continuation.

Clear decision frameworks and procedures, early involvement of aviation partners, transparency, and proportionate responses were perceived as incentives for aviation partners’ participation. Such procedures could include agreeing in advance on data access, reporting, communication, and responsibilities following a detection. Decision frameworks can make responses more predictable for aviation partners, though they cannot promise that a detection will not result in investigation, additional surveillance, or control measures, including travel restrictions which remain appropriate in some circumstances.

Participants described the need for layered systems within the airport, able to nimbly transition between continuous monitoring layers, and event-triggered surveillance on smaller pools of contributors. This is consistent with the broader literature [9], and empirical evidence from a study conducted in Frankfurt comparing sampling levels within the airport [28]. These modalities could also be complemented by air sampling in the future, which has been shown to be a possible complement to wastewater and clinical testing in the airport [29]. The coordination of systems internationally will require a deliberate focus from an authoritative supranational organization, though bottom-up multilateral approaches will be valuable in the meantime to create leverageable proofs-of-concept and guidance. This is important as the absence of global data standards and data sharing channels continues to constrain global efforts.

As such, institutionalizing surveillance relies on partly different factors than program creation, including stable funding, established partnerships, clear governance and decision-making arrangements, operational readiness, and evidence that the information generated is useful for public health action. Our findings are consistent with the CFIR Outcomes Addendum’s emphasis on planning for sustainment from the earliest stages of implementation [25]. The conclusions from this study are meant to contribute to the transition of the literature on aviation-based genomic surveillance toward the practical conditions for implementation and institutionalization of these systems. Likewise, these conclusions aim to support efforts to institutionalize and coordinate aviation-based genomic systems, including ongoing coordination work in the European Union and comparable regional initiatives.

### What results mean for practice and policy

- Systems should be built around cost neutrality for aviation partners, rather than direct payment.
- Actions that will follow a detection should be agreed before deployment, with aviation partners involved in setting them.
- Anonymity should be a property of the sampling and reporting design, not an assurance.
- Flexible funding mechanisms allowing experimentation are central to innovating in times of crises. Sustaining programs beyond emergencies requires a transition to stable funding.
- Maintaining relationships and site access outside of pandemics is essential for systems to be scalable and ready for future threats.
- International benchmarks of systems and perspectives from actors should continue to be consolidated, to leverage experience and advocate for funding.
- Bilateral and multilateral cooperation on cross-border surveillance in aviation settings are important to demonstrate feasibility of international cooperation, and establish best practices for data sharing.

### Strengths and limitations

This study brings together perspectives across public health agencies, private implementing partners, airlines, airports, funders and international organizations, across 11 countries and four global regions. It includes testimonies from the aviation industry, which are seldom represented in the literature. Transcripts were independently coded by two researchers, and mapped onto the CFIR framework.

However, the study should be considered in the context of its limitations. Coverage of airlines and airports remained limited, in particular in contrast with their centrality to our research question. Recruitment from this sector was difficult, which could reflect concerns around being associated with these initiatives, which participants described. To mitigate this, we included airline participants with authoritative roles in aviation medical associations, who had a broad perspective on their industry. Likewise, airport representatives were chosen across different functions within airport management; one very operational and focused on the management of one terminal, the other with a corporate role in the management of several national airports. Findings on aviation partners were triangulated using the whole diversity of stakeholders included in this study.

Geographic coverage was also limited. While our study includes experts from 11 different countries, the African, East-Asian and South-East Asian regions were not represented, although aviation genomic surveillance initiatives have been described there. The represented regions in this study are where aviation genomic surveillance was first experimented during the COVID-19 pandemic, which encouraged the documentation of these programs under a research lens [9]. Differences in the maturity, objectives and institutional contexts of surveillance programs may have contributed to variations in recruitment. As such, our findings may not fully reflect implementation experiences in underrepresented regions.

## Data Availability

The data underlying this study consist of qualitative interviews with experts involved in the design, implementation, and operation of aviation-based genomic surveillance systems. Due to the specialized nature of the field and the relatively small community of experts involved, the full interview transcripts cannot be made publicly available without risking the identification of participants and their affiliated institutions, even after removal of direct identifiers. This restriction is necessary to protect participant confidentiality. Relevant de-identified excerpts supporting the findings are provided within the manuscript.

## Acknowledgments

The authors would like to thank all study participants for sharing their time, expertise and experiences.

## Supporting information

S1 Checklist. COREQ checklist. Consolidated criteria for reporting qualitative research (COREQ), with the manuscript page where each item is reported.

S2 Appendix. Interview guide. Semi-structured interview guide used for all interviews.

